# Clinical Outcomes and SCORTEN in Toxic Epidermal Necrolysis and Stevens-Johnson Syndrome/TEN (SJS/TEN) Overlap: A Retrospective Study

**DOI:** 10.64898/2026.12.05.26369727

**Authors:** Marzieh Pirzadeh, Negin Rahimi, Fatemeh Ameli, Mohammad Mahdi Mehrabi, Sara Ashtari, Hirad Houjaghani, Hamidreza Mahmoudi

## Abstract

Toxic epidermal necrolysis (TEN) and Stevens-Johnson syndrome/TEN (SJS/TEN) overlap are rare, severe mucocutaneous reactions with substantial morbidity and mortality. Data on affected populations and prognostic tools remain limited outside Western cohorts. To characterize patients with TEN and SJS/TEN overlap and evaluate associations between SCORTEN and in-hospital outcomes. This retrospective study included 68 patients with TEN or SJS/TEN overlap admitted to two tertiary hospitals in Tehran, Iran, between 2012 and 2024. Demographic, clinical, and laboratory data were extracted from medical records, and SCORTEN was calculated using parameters recorded within 24 hours of admission. Thirty-nine patients (57.3%) had TEN and 29 (42.6%) had SJS/TEN overlap. Median age was 40 years and 58.8% were female. Antibiotics and antiepileptic drugs were the most frequently suspected culprit agents. ICU admission occurred in 54.4%, septic shock in 10.3%, and in-hospital mortality in 8.8%. Non-survivors had significantly higher SCORTEN scores, heart and respiratory rates, glucose and urea levels, and lower bicarbonate and platelet levels than survivors. Higher SCORTEN scores were significantly associated with mortality and septic shock, but not ICU admission and length of stay. The retrospective design, small sample size, and two-center setting may limit generalizability. Higher SCORTEN scores were associated with mortality and septic shock, supporting its value for early risk stratification. Respiratory rate, systolic blood pressure, and laboratory parameters may provide complementary prognostic information.

## 1 Introduction

Toxic epidermal necrolysis (TEN) and Stevens-Johnson syndrome (SJS) are rare, severe, predominantly drug-induced mucocutaneous reactions. (1–4) They are characterized by CD8+T cell-mediated keratinocyte apoptosis resulting in widespread epidermal detachment, mucosal eruptions, and systemic complication. (1, 5, 6) Their annual incidence is approximately from 0.9 to 1.8 per million, (1, 4) with reported mortality ranging from 1-5% in SJS patients (7) to over 40% in TEN, particularly among older patients and those with comorbidities. (8, 9) SJS, TEN, and SJS/TEN overlap syndrome are variants within a continuous spectrum. Identifying these is based on the body surface area (BSA) involved: SJS refers to < 10% skin detachment, TEN refers to > 30%, and SJS/TEN overlap to 10–30% skin involvement of BSA. (10, 11)

Common triggers include sulfonamide antibiotics, allopurinol, anticonvulsants, and nonsteroidal anti-inflammatory drugs (NSAIDs). (1, 10) Infections, including HIV, Mycoplasma pneumonia, and herpes simplex virus, have also been associated with SJS and TEN. (12–15)

SJS/TEN typically begins with nonspecific prodromal symptoms like malaise, fever, vomiting, and eye irritation, followed by rapidly progressive erythematous lesions, blistering, epidermal detachment, and mucosal involvement. (6, 16) Survivors may experience long-term complications, including dyspigmentation, scarring, and ophthalmologic, respiratory, and genitourinary sequelae. (7, 17)

Supportive management for TEN and SJS is comparable to that for severe burns. (18, 19) As the skin barrier is extensively disrupted, TEN and SJS patients are susceptible to hypothermia, infection, sepsis, fluid loss, multi-organ failure, and death. Therefore, multidisciplinary care in a burn / intensive care unit is the cornerstone of treatment to prevent the sequelae. (19–21)

Elimination of the offending drug, adequate fluid replacement, wound care, infection prophylaxis, pain management, and respiratory support are crucial. (5, 18, 19, 22) There is no particular pharmacological treatment proven to be effective ubiquitously. However, systemic agents including intravenous immunoglobulin (IVIg), corticosteroids, cyclosporin, or TNF-α antagonists are used to help suppress the immune system. (19, 22, 23)

SCORTEN (Severity of illness score for toxic epidermal necrolysis) is one of the most well-known scoring systems to predict in-hospital mortality in SJS/TEN patients. (24) It is composed of seven individual variables including age > 40, malignancies, pulse rate (PR)>120 beats per minute, initial extent of epidermal detachment >10%, serum urea (> 10mmol/l), glucose ( >14mmol/l), and bicarbonate ( <20mmol/l) levels. The mortality rate escalates from below 5% with a score of 0-1 to over 90% with a minimum score of 5 (1, 25). Despite being the best-validated prognostic tool, (25) SCORTEN has been shown to either overestimate or underestimate mortality in certain populations. (26, 27)

Given the significant morbidity and mortality associated with TEN/SJS, and the limited number of studies conducted on these patients and their treatment outcomes, the present study aimed to describe the demographic characteristics, clinical presentation, laboratory and histopathological findings, suspected culprit medications, treatment strategies, and in-hospital outcomes of affected patients. Furthermore, we aimed to identify factors associated with in-hospital mortality to improve risk stratification and support evidence-based clinical management of these life-threatening conditions.

## 2 Materials and Methods

### 2.1 Study design and study population

This retrospective observational study included patients hospitalized with a confirmed diagnosis of TEN or SJS/TEN overlap at two tertiary Hospital, Tehran, Iran, between 2012 and 2024.

Diagnosis was based on clinical features, BSA involvement, and pathology reports. Patients with SJS/TEN overlap (10–30% BSA involvement) or TEN (>30% BSA involvement) and complete medical records were included. Patients with incomplete clinical, laboratory, or outcome data, as well as those transferred to other centers with unavailable final outcomes, were excluded. Demographic characteristics, underlying comorbidities, malignancy, admission clinical manifestations and laboratory findings, suspected culprit medications, treatment, outcomes were extracted from patient’s medical records using a standardized data collection form.

The suspected culprit drug was identified based on medication exposure during the 8 weeks preceding disease onset, considering the temporal relationship between drug exposure and onset and the clinical attribution documented in the medical records. Recorded outcomes included ICU admission, septic shock, length of hospital stay, and in-hospital mortality. Septic shock was identified based on the diagnosis documented by the treating physicians in the patients’ medical records.

The study was approved by the relevant Institutional Review Board (IRB). The name of the institution and ethics approval number have been withheld for double-anonymized peer review.

### 2.2 SCORTEN assessment

We used SCORTEN in this study in order to predict disease severity and mortality. SCORTEN ranges from 0 to 7, with higher scores indicating higher predicted mortality risk. SCORTEN consists of seven components, with one point assigned for each of the following criteria: age >40 years, presence of malignancy, epidermal detachment >10% of BSA, pulse rate ≥ 120 beats/min, serum urea nitrogen > 28 mg/dL or serum urea > 60 mg/dL, serum bicarbonate ˂ 20 mmol/L, and serum glucose >14mmol/L or 252 mg/dL.

SCORTEN was calculated in this study based on the clinical and laboratory parameters within the first 24 hours of hospital admission. The calculated SCORTEN was subsequently evaluated in relation to in-hospital mortality, ICU admission, septic shock, and length of hospital stay.

### 2.3 Statistical Analysis

Statistical analyses were performed using IBM SPSS Statistics for Windows, version 27.0 (IBM Corp., Armonk, NY, USA). Categorical variables were summarized as frequencies and percentages. Continuous variables were assessed for normality using the Shapiro-Wilk test, histograms, and Q-Q plots and were reported as mean ± standard deviation or median with interquartile range (IQR), as appropriate. Between-group comparisons were conducted using the independent-samples t-test for approximately normally distributed variables and the Mann-Whitney U test for non-normally distributed or ordinal variables. Categorical variables were compared using Pearson’s chi-square test or Fisher’s exact test when expected cell frequencies were small. The relationship between SCORTEN and clinical outcomes, including in-hospital mortality, intensive care unit (ICU) admission, and septic shock, was assessed using appropriate comparative tests. The correlation between SCORTEN and length of hospital stay were assessed using Spearman’s rank correlation coefficient. All tests were two-sided, and a *p*-value <0.05 was considered statistically significant. No missing data were present in the final analytic cohort; therefore, no data imputation was required.

Given the small number of deaths, multivariable regression analysis was not performed to avoid model overfitting and unstable estimates.

## 3 Results

A total of 68 patients with TEN or SJS/TEN overlap were included. Of these, 39 patients (57.3%) were diagnosed with TEN and 29 (42.6%) with SJS/TEN overlap. Median age was 40 years (interquartile range [IQR], 32–63; range, 8–89), and 40 patients (58.8%) were female. The most frequently documented comorbidities were neuropsychiatric disorders and malignancy, each affecting 17 patients (25%) and 18 patients (26.5%) respectively. Cardiovascular disease, and Diabetes mellitus were each reported in 5 patients (7.3%). Besides, 7 patients (10.3%) had a history of recent infection.

The median interval from symptom onset to diagnosis was 5 days (IQR, 3–7), and the median length of hospitalization was 11.5 days (IQR, 7.3–16). The median SCORTEN was 2.5 (IQR, 1–4; range, 1–7). Baseline clinical and laboratory characteristics are presented in Table 1.

**Table 1.** Baseline demographic, clinical, and laboratory characteristics of the study population.

| **Characteristic** | **Overall cohort,** *N* = 68 |
|---|---|
| **Demographic and diagnostic characteristics** |  |
| Age, years | 40 [32–63] |
| Female sex | 40 (58.8) |
| Male sex | 28 (41.2) |
| TEN | 39 (57.3) |
| SJS/TEN overlap | 29 (42.6) |
| **Comorbidities** |  |
| Neuropsychiatric disease | 17 (25) |
| Malignancy | 18 (26.5) |
| Hypertension | 10 (14.7) |
| Cardiovascular disease | 5 (7.3) |
| Diabetes mellitus | 5 (7.3) |
| Kidney disease | 4 (5.9) |
| Crystal arthropathy | 4 (5.9) |
| Liver disease | 3 (4.4) |
| Hypothyroidism | 3 (4.4) |
| Thalassemia | 3 (4.4) |
| Chronic pulmonary disease | 3 (4.4) |
| Thromboembolic disease | 3 (4.4) |
| Hyperlipidemia | 2 (2.3) |
| Recent infection | 7 (10.3) |
| **Admission clinical measurements** |  |
| Temperature, °C | 37.6 [37.0–38.3] |
| Systolic blood pressure, mmHg | 119.7 ± 17.5 |
| Diastolic blood pressure, mmHg | 73.9 ± 13.3 |
| Respiratory rate, breaths/min | 18 [17.25–22] |
| Pulse rate, beats/min | 100.9 ± 18.5 |
| **Admission laboratory measurements** |  |
| White blood cell count, cells/µL | 7,900 [5,450–10,000] |
| Hemoglobin, g/dL | 12.0 [10.9–13.08] |
| Platelet count, ×10<sup>3</sup>/µL | 230 [155.5–285.75] |
| Urea, mg/dL | 35 [24.2–58] |
| Bicarbonate, mmol/L | 22 [19-25] |
| Creatinine, mg/dL | 0.90 [0.80–1.10] |
| AST, U/L | 39 [30.2-95.7] |
| ALT, U/L | 61.5 [39.5-124.5] |
| ALP, U/L | 180.5 [111.2–303.7] |
| Serum glucose, mg/dL | 126 [96.2-184.8] |
| **Disease course** |  |
| SCORTEN | 2.5 [1–4] |
| Symptom onset-to-diagnosis interval, days | 5 [3–7] |
| Length of hospital stay, days | 11.5 [7.3–16] |

Antibiotics were the most commonly suspected culprit medications (28/68, 41.2%), followed by antiepileptic drugs in 24 cases (35.3%). NSAIDs/analgesics and corticosteroids were each implicated in 8 cases (11.8 %), and psychiatric medications in 7 patients (10.3%). Among antibiotic, cephalosporins were the most frequently implicated (14/68, 20,6%), followed by penicillins (8/68, 11.8%), and fluoroquinolones (6/68, 8.8%). Among antiepileptic drugs, carbamazepine was the most frequent (8/68, 11.8%), followed by phenytoin and lamotrigine (7/68, 10.3%). Among psychiatric medications, sertraline was the most frequently used drug (3/68, 4.4%), followed by quetiapine (2/68, 2.9%). The distribution of other suspected medications is presented in table 2.

**Table 2.** Suspected culprit drugs, treatment regimens, mucosal involvement, and clinical outcomes.

| **Characteristic** | *n***(%)** |
|---|---|
| **Suspected culprit medication** |  |
| Antibiotics | 28 (41.2) |
| Antiepileptic drugs | 24 (35.3) |
| Corticosteroids | 8 (11.8) |
| NSAIDs/ Analgesics | 8 (11.8) |
| Psychiatric medications | 7 (10.3) |
| Chemotherapeutic agents | 6 (8.8) |
| Cardiovascular drugs | 4 (5.9) |
| Antiviral agents | 4 (5.9) |
| COVID-19 vaccine | 4 (5.9) |
| Allopurinol | 3 (4.4) |
| Respiratory medications | 3 (4.4) |
| Other medications/agents* | 10 (14.7) |
| **Treatment regimen** |  |
| Corticosteroid only | 19 (28) |
| Corticosteroid plus IVIG | 17 (25) |
| Corticosteroid plus IVIG plus cyclosporine | 11 (16.2) |
| Corticosteroid plus cyclosporine | 8 (11.8) |
| IVIG only | 4 (5.9) |
| Supportive care only | 4 (5.9) |
| Cyclosporine only | 2 (2.9) |
| Other combination therapies* | 3 (4.4) |
| **Mucosal involvement** |  |
| Oral | 61 (89.7) |
| Ocular | 48 (70.6) |
| Genital | 36 (52.9) |
| **Clinical outcomes** |  |
| Intensive care unit admission | 37 (54.4) |
| Septic shock | 7 (10.3) |
| In-hospital death | 6 (8.8) |

IVIG, intravenous immunoglobulin. \* Other implicated agents included amphotericin B (n=2), diphenhydramine (n=2), and several single agent exposures. \* Other combination therapies included cyclosporine plus IVIG (n=1) and infliximab plus IVIG plus corticosteroid (n=2).

**Table 3.** Comparison of clinical and laboratory characteristics between survivors and nonsurvivors.

| **Variable** | **Survivors,** *n* = 62 | **Nonsurvivors,** *n* = 6 | *p***-value** |
|---|---|---|---|
| Age, years | 39 (32-63) | 63.5 (42-68.2) | 0.160 |
| SCORTEN | 2 [1–4] | 5 [3.2–6.2] | **0.006** |
| Temperature, °C | 37.7 [37.0–38.3] | 37.1 [36.7–38.2] | 0.620 |
| Diastolic blood pressure, mmHg | 74.5 ± 12.9 | 64.5± 17.1 | 0.146 |
| Systolic blood pressure, mmHg | 120.9 ± 17.1 | 101.5± 15.8 | **0.031** |
| Respiratory rate, breaths/min | 18 [17–20.2] | 27.5 [22.7–29.2] | **<0.001** |
| Pulse rate, beats/min | 98.8 ± 17.8 | 123.5 ± 5.1 | **<0.001** |
| White blood cell count, cells/µL | 8,000 [5,550–10,275] | 6,500 [3,600–10,425] | 0.367 |
| Hemoglobin, g/dL | 12.0 [10.9–13.0] | 12.5 [10.4–14.2] | 0.605 |
| Platelet count, ×10<sup>3</sup>/µL | 238 [160.7–298.7] | 155 [85.2–215.2] | **0.024** |
| Urea, mg/dL | 33 [23–51.2] | 66.5 [54.7-126.7] | **<0.001** |
| Bicarbonate, mmol/L | 23 [19-25] | 14.5 [13.7-16.5] | **<0.001** |
| Creatinine, mg/dL | 0.90 [0.80–1.1] | 0.90 [0.87–1.18] | 0.825 |
| AST, U/L | 38 [28-93.2] | 63 [45.7-528.2] | 0.070 |
| ALT, U/L | 60 [37.8-123.5] | 91.5 [52.5-381] | 0.130 |
| ALP, U/L | 170.5 [108-283.5] | 302.5 [185-647.7] | 0.074 |
| Serum glucose, mg/dL | 113 [96–156.5] | 288.5 [256–435] | **<0.001** |
| Symptom onset-to-diagnosis interval, days | 5 [3–7] | 5.5 [3.8–7] | 0.712 |
| Length of hospital stay, days | 12 [8.8–16] | 6.5 [5.8–38.5] | 0.576 |

Values are mean ± standard deviation or median [IQR]. Approximately normally distributed variables were compared using independent-samples *t*-tests; non-normally distributed or ordinal variables were compared using Mann–Whitney *U*tests. Exact two-sided *p*-values are reported for Mann–Whitney comparisons where available.

Regarding treatment, corticosteroid monotherapy was the most frequently used regimen (19 patients, 28%), followed by corticosteroid plus IVIG (17 patients, 25%), and triple therapy with corticosteroid plus IVIG plus cyclosporine (11 patients, 16.2%). Other treatment regimens are detailed in table 2.

Oral mucosal involvement was the most frequent mucosal manifestation, occurring in 61 patients (89.7%). Ocular and genital involvement were documented in 48 patients (70.6%) and 36 patients (52.9%), respectively. 37 patients (54.4%) required ICU admission, 7 patients (10.3%) developed septic shock, and 6 patients died during hospitalization, corresponding to an in-hospital mortality rate of 8.8%.

Nonsurvivors had significantly higher SCORTEN scores than survivors (median 5 [IQR, 3.2-6.2] vs 2 [IQR, 1-4], p= 0.006), respiratory rate (27.5 [22.7-29.2] vs 18 [17-20.2] breaths/min, p ˂0.001), pulse rate (123.5 ± 5.1vs. 98.8 ± 17.8beats/min, p ˂0.001), and serum glucose levels (288.5 [256–435]vs 113 [96-156.5] mg/dL, p ˂0.001).

Besides, nonsurvivors had significantly lower systolic blood pressure (101.5± 15.8 vs. 120.9± 17.1 mmHg. P=0.031), platelet count (155 [IQR, 85.2–215.2] vs 238 [160.7–298.7] ×10³/µL; *p* = 0.024), and bicarbonate levels (14.5 [13.7-16.5] vs 23 [19-25] mmol/L p ˂0.001). Serum urea was also significantly higher among these groups (66.5 [54.7-126.7] vs. 33 [23–51.2]mg/dL, p ˂0.001).

No significant differences were observed in age, temperature, diastolic blood pressure, white blood cell count, hemoglobin, creatinine, liver enzymes, symptom onset to diagnosis interval, and length of hospital stay.

Considering categorical characteristics, ICU admission and septic shock were associated with in-hospital mortality significantly. All nonsurvivors were admitted to ICU compared with 50% of survivors (p=0.028). Septic shock also demonstrated a strong association with mortality. Four of 7 patients who developed septic shock died during hospitalization (57.1%). Besides, septic shock development was more frequent among nonsurvivors (66.7% vs. 4.8%, p =0.045), occurring in 4 of 6 nonsurvivors and 3 of 62 survivors.

No significant mortality associations were observed for sex, other comorbidities, or ocular, genital, or oral involvement. Malignancy was more frequent among nonsurvivors than survivors (66.7% vs 22.6%, p=0.038). Detailed continuous-variable comparisons are presented in Table 4. SCORTEN was significantly higher among patients who developed septic shock (median 4 [IQR, 4-6] vs 2 [IQR, 1-4], p=0.001), and among nonsurvivors (median 5 [IQR, 3.2-6.2] vs 2 [IQR, 1-4], p=0.006). However, no significant correlation was found between SCORTEN score and ICU admission (p=0.197) as well as length of hospital stay (Spearman’s rho= 0.013, p=0.919).

**Table 4.** Categorical characteristics according to in-hospital survival.

| **Characteristic** | **Survivors,** *n* = 62 | **No survivors,** *n* = 6 | *p***-value** |
|---|---|---|---|
| Female sex | 38 (61.3) | 2 (33.3) | 0.220 |
| Hypertension | 10 (16.1) | 0 (0.0) | 0.581 |
| Cardiovascular disease | 4 (6.4) | 0 | 1.000 |
| Diabetes mellitus | 5 (8.1) | 0 (0.0) | 1.000 |
| Neuropsychiatric disease | 17 (27.4) | 0 (0.0) | 0.325 |
| Malignancy | 14 (22.6) | 4 (66.7) | **0.038** |
| Kidney disease | 4 (6.4) | 0 | 1.000 |
| liver disease | 3 (4.8) | 0 | 1.000 |
| Hypothyroidism | 3 (4.8) | 0 | 1.000 |
| Thalassemia | 3 (4.8) | 0 | 1.000 |
| Chronic pulmonary disease | 2 (3.2) | 1 (16.7) | 0.245 |
| Thromboembolic disease | 2 (3.2) | 1 (16.7) | 0.245 |
| Crystal arthropathy | 4 (6.4) | 0 | 1.000 |
| Hyperlipidemia | 2 (3.2) | 0 | 1.000 |
| Recent infection | 6 (9.7) | 1 (16.7) | 0.493 |
| Ocular involvement | 43 (69.3) | 5 (83.3) | 0.662 |
| Genital involvement | 32 (51.6) | 4 (66.7) | 0.676 |
| Oral involvement | 55 (88.7) | 6 (100) | 1.000 |
| ICU admission | 31 (50) | 6 (100) | **0.028** |
| Septic shock | 3 (4.8) | 4 (66.7) | **0.045** |

Values are *n* (% within survival category). Two-sided Fisher’s exact tests were used when expected cell counts were small; Pearson chi-square tests were used otherwise. ICU, intensive care unit; TEN, toxic epidermal necrolysis.

**Table 5.** Association between SCORTEN and clinical outcomes.

| **Outcome** | **Group** | **SCORTEN** | **P value** |
|---|---|---|---|
| Hospital death | Alive (n=62)<br>Dead (n=6) | 2 [1-4]<br>5 [3.2-6.2] | **0.006** |
| ICU admission | No (n=31)<br>Yes (n=37) | 2 [1-2]<br>2 [1.5-4] | 0.197 |
| Length of hospital stay | Spearman’s p= 0.013 |  | 0.919 |
| Septic shock | No (n=61)<br>Yes (n=7) | 2 [1-4]<br>4 [4-6] | **0.001** |

## 4 Discussion

This study characterized 68 patients with TEN and SJS/TEN overlap treated at two tertiary referral centers in Tehran. In-hospital mortality was 8.8%, more than half required ICU admission, and higher SCORTEN scores within the first 24 hours were significantly associated with mortality and septic shock. The cohort had a median age of 40 years and slight female predominance, whereas recent larger cohorts reported older populations; a 150-patient Moscow cohort had a median age of 50 years, (28) and a 12-center, 166-patient cohort reported a mean age of approximately 51 years. (29)

Antibiotics and antiepileptic medications were the most frequently suspected culprit-drug groups (41.2% and 35.3%, respectively), consistent with medication classes commonly reported as triggers of TEN/SJS-TEN. (30) Jangid et al. reported antibiotics as the leading implicated drug groups (37.5%), followed by anticonvulsants (22.5%). (31) Similarly, a 2022 Iranian study from Isfahan identified carbamazepine and lamotrigine among the most frequently implicated medications in adults with drug-induced SJS/TEN. (32) Allopurinol, a well-recognized culprit in several Asian cohorts, accounted for a comparatively small proportion of cases here (4.4%), in contrast to cohorts from Thailand and other South/Southeast Asian centers where allopurinol and trimethoprim-sulfamethoxazole predominate. (33)

### 4.1 Mortality in Comparison with Previous Studies

The 8.8% in-hospital mortality in our cohort was lower than mortality reported in several previous studies, although differences in follow-up and case mix limit direct comparisons. Sekula et al. reported all-cause mortality of 23% at 6 weeks and 34% at 1 year in a European SJS/TEN cohort. (9) The Pan-European ToxiTEN study reported a 6-week mortality of 20.8%, (30) while Erduran et al. reported an overall mortality of 24.1% in a recent multicenter cohort of 166 patients with SJS, SJS/TEN overlap, and TEN. (29) In a large US inpatient analysis, mortality was 14.4% in SJS/TEN overlap and 15.3% in TEN, compared with 5.4% in SJS. (34) Differences in phenotype, case mix, clinical setting, and sample size may partly account for the lower mortality observed in our cohort.

### 4.2 SCORTEN and Mortality-Associated Factors

Higher SCORTEN scores were significantly associated with mortality and septic shock but not ICU admission or length of stay. This pattern is consistent with recent evaluations reaffirming SCORTEN as the best-validated bedside mortality tool while also confirming its known blind spots. (28) Torres-Navarro et al. reported reasonable overall performance of SCORTEN for mortality prediction, with accuracy varying according to factors including patient age and study period. (27) Moreover, Bansal et al. found that the predictive performance of SCORTEN may vary according to population characteristics and the timing of assessment providing better prognostic performance than assessment on day 1 alone. (26) Thus, although SCORTEN remains useful for early mortality risk stratification, its performance may vary across populations and assessment times.

Several individual SCORTEN components also differed substantially between survivors and nonsurvivors. Nonsurvivors had higher serum urea (66.5 vs 33 mg/dL, p˂0.001), glucose (288.5 vs 113 mg/dL), and pulse rate (123.5 vs 98.8 beats/min), and lower bicarbonate (14.5 vs 23 mmol/L; all p<0.001). These findings are consistent with the meta-analysis by Liu et al., which reported significant associations between mortality and the conventional SCORTEN variables, including urea, bicarbonate, glucose, and heart rate. (35) In contrast, serum creatinine was similar between nonsurvivors and survivors in our cohort (0.90 vs 0.90 mg/dL, p=0.825), whereas Liu et al. identified elevated creatinine as a mortality-associated prognostic marker beyond the conventional SCORTEN variables. (35)On the other hand, a recent systematic review and meta-analysis has identified mortality predictors not captured by SCORTEN’s seven variables, including preexisting renal disease, respiratory involvement, diabetes mellitus, sepsis, and overall comorbidity burden, each of which showed a substantial pooled association with mortality in a 2025 meta-analysis. (36) Median respiratory rate was substantially higher among nonsurvivors than survivors (27.5 vs 18 breaths/min, p˂0.001), whereas mean systolic blood pressure was lower (101.5 vs 120.9 mmHg, p=0.031). Median platelet count was also significantly lower among nonsurvivors (155 vs 238 ×10³/µL, p=0.024). Stewart et al., in a recent systematic review and meta-analysis, identified respiratory involvement among the non-SCORTEN factors associated with mortality, (36) although respiratory rate itself was not specifically evaluated. Evidence directly linking admission systolic blood pressure with mortality in SJS/TEN remains limited; therefore, the difference observed in our cohort should be considered exploratory. Moreover, thrombocytopenia has previously been associated with poor prognosis in TEN, (37) providing some context for the lower platelet counts observed among nonsurvivers in our cohort.

Newer tools such as CRISTEN incorporate additional clinical variables, including causative drug class and specific mucosal sites, without requiring laboratory values, have also been proposed partly in response to these recognized gaps. (38) Our findings similarly suggest that clinically relevant prognostic information may extend beyond conventional SCORTEN variables.

Septic shock was strongly associated with mortality, occurring in two-thirds of nonsurvivors compared with <5% of survivors. Stewart et al. identified sepsis as one of the non-SCORTEN factors associated with mortality in their systematic review and meta-analysis. (36) Furthermore, Wasuwanich et al. also reported an association between sepsis and mortality in hospitalized patients with SJS/TEN. (34) These findings emphasize the importance of infection surveillance and early recognition of sepsis.

Malignancy was more frequent among nonsurvivors than survivors (66.7% vs 22.6%). Previous studies have similarly associated malignancy with mortality in SJS/TEN. A 2026 Moscow cohort found malignancy carried an adjusted hazard ratio of 3.57 for in-hospital death, (28) while a 14-year Thai cohort reported malignancy as an independent predictor with a risk ratio of 3.34, (33), Furthermore, Liu et al. reported an association between malignancy and inpatient mortality in their analysis of the individual SCORTEN variables. (35) Similarly, Wasuwanich et al. identified malignant neoplasms among the factors associated with mortality in a large US inpatient population. (34) Thus, the higher frequency of malignancy among nonsurvivors in our cohort is consistent with previous evidence.

### 4.3 Treatment Patterns and Current Evidence

Systemic treatment was heterogeneous. Corticosteroid monotherapy was the most common (28%) followed by corticosteroids plus IVIG (25%) and triple therapy with corticosteroid, IVIG and cyclosporine (16.2%). Therapeutic heterogeneity was also evident in the Pan-European ToxiTEN study, in which supportive care, systemic corticosteroids, IVIG, and cyclosporine were used in 38.2%, 35.4%, 23.6%, and 10.4% of patients, respectively. (30) Furthermore, the 2022 Cochrane review concluded that evidence for systemic interventions was limited, with low or very low certainity for several treatment comparisons. (39) A recent meta-analysis found that among agents compared with supportive care, only etanercept showed a statistically significant mortality benefit, while overall evidence for the superiority of immunomodulator therapy remained inconclusive. (40)

Treatment allocation in our study was neither randomized nor adjusted for baseline disease severity; therefore, confounding by indication cannot be excluded. Treatment patterns should consequently be interpreted descriptively and cannot establish the relative benefits or harms of individual regimens.

### 4.4 Limitations

This study has several limitations that warrant consideration. First, its retrospective, two-center design within a single country limits generalizability to other populations and healthcare settings. Second, the sample included only 68 patients, with only six in-hospital deaths. Consequently, multivariable regression was not performed, and the mortality-associated findings represent unadjusted associations rather than independent prognostic factors. Third, referral patterns to tertiary dermatology/burn units may have introduced selection bias toward more severe cases. Fourth, treatment was not standardized or randomized, and the decade-long enrollment window (2012–2024) may span evolving supportive-care practices that we could not account for. Finally, as in most TEN/SJS-TEN cohorts, many patients had multiple concurrent drug exposures, which introduces inherent uncertainty into culprit-drug attribution despite the use of standardized clinical criteria.

## 5 Conclusion

In this two-center cohort of patients with TEN and SJS/TEN overlap, in-hospital mortality was 8.8%. Higher SCORTEN scores were significantly associated with mortality and septic shock, supporting its continued utility for early mortality risk stratification. Several additional clinical and laboratory characteristics differed significantly between survivors and non-survivors. Malignancy, a component of SCORTEN, and septic shock were more frequently observed among non-survivors. These findings support the clinical relevance of early severity assessment with SCORTEN while identifying additional mortality-associated variables that warrant further investigation. Larger prospective multicenter studies are needed to further evaluate SCORTEN and complementary prognostic factors and to strengthen the evidence base for optimal systemic treatment of TEN/SJS-TEN.

## Data Availability

The datasets generated and/or analyzed during the current study are available from the corresponding author upon reasonable request.

## Acknowledgements

We thank the participants of the study

## Author contribution

Marzieh Pirzadeh: Conceptualization, Methodology, Data curation, Data analysis, Project Administration, Funding Acquisition, Formal analysis, Investigation, Drafting the manuscript, Visualization. Negin Rahimi: Data curation, Investigation, Drafting the manuscript. Fatemeh Ameli: Drafting the manuscript, Review & editing, Validation. Sara Ashtari: Data curation, Investigation. Mohammad Mahdi Mehrabi: Data curation, Investigation. Hirad Houjaghani: Data curation, Drafting the manuscript. Hamidreza Mahmoudi: Conceptualization, Methodology, Supervision, Project administration, Review & editing. All authors have reviewed and agreed upon all versions of the manuscript before submission and during revision, agree on the journal to which it has been submitted, and accept accountability for the content and integrity of the published work.

## Ethical Approval

The study was approved by the Ethics Committee of Tehran University of Medical Sciences, Tehran, Iran. (IR.TUMS.MEDICINE.REC.1403.042).

## Author Approval

All authors have seen and approved the manuscript

## Declaration of AI and AI-assisted technologies in the manuscript preparation process

During the preparation of this work the authors used Claude 3.5 sonnet in order to assist with grammar checking and enhance the academic quality of the manuscript. After using this tool, the authors reviewed and edited the content as needed and takes full responsibility for the content of the published article.

## References

1. Harris V, Jackson C, Cooper A. Review of toxic epidermal necrolysis. International Journal of Molecular Sciences. 2016;17(12):2135.

2. Hasegawa A, Abe R. Recent advances in managing and understanding Stevens-Johnson syndrome and toxic epidermal necrolysis. F1000Research. 2020;9:F1000 Faculty Rev-612.

3. Papp A, Sikora S, Evans M, Song D, Kirchhof M, Miliszewski M, Dutz J. Treatment of toxic epidermal necrolysis by a multidisciplinary team. A review of literature and treatment results. Burns. 2018;44(4):807–15.

4. Kuijper E, French L, Tensen C, Vermeer M, Bouwes Bavinck J. Clinical and pathogenic aspects of the severe cutaneous adverse reaction epidermal necrolysis (EN). Journal of the European Academy of Dermatology and Venereology. 2020;34(9):1957–71.

5. Chave T, Mortimer N, Sladden M, Hall A, Hutchinson P. Toxic epidermal necrolysis: current evidence, practical management and future directions. British Journal of Dermatology. 2005;153(2):241–53.

6. Charlton OA, Harris V, Phan K, Mewton E, Jackson C, Cooper A. Toxic epidermal necrolysis and Steven–Johnson syndrome: a comprehensive review. Advances in wound care. 2020;9(7):426–39.

7. Schwartz RA, McDonough PH, Lee BW. Toxic epidermal necrolysis: Part II. Prognosis, sequelae, diagnosis, differential diagnosis, prevention, and treatment. Journal of the American Academy of Dermatology. 2013;69(2):187. e1-. e16.

8. Hsu DY, Brieva J, Silverberg NB, Silverberg JI. Morbidity and mortality of Stevens-Johnson syndrome and toxic epidermal necrolysis in United States adults. Journal of Investigative Dermatology. 2016;136(7):1387–97.

9. Sekula P, Dunant A, Mockenhaupt M, Naldi L, Bouwes Bavinck JN, Halevy S, et al. Comprehensive survival analysis of a cohort of patients with Stevens-Johnson syndrome and toxic epidermal necrolysis. J Invest Dermatol. 2013;133(5):1197–204.

10. Lissia M, Mulas P, Bulla A, Rubino C. Toxic epidermal necrolysis (Lyell’s disease). Burns. 2010;36(2):152–63.

11. Bastuji-Garin S, Rzany B, Stern RS, Shear NH, Naldi L, Roujeau J-C. Clinical classification of cases of toxic epidermal necrolysis, Stevens-Johnson syndrome, and erythema multiforme. Archives of dermatology. 1993;129(1):92–6.

12. Harr T, French LE. Toxic epidermal necrolysis and Stevens-Johnson syndrome. Orphanet journal of rare diseases. 2010;5(1):39.

13. Roujeau J-C, Kelly JP, Naldi L, Rzany B, Stern RS, Anderson T, et al. Medication use and the risk of Stevens–Johnson syndrome or toxic epidermal necrolysis. New England Journal of Medicine. 1995;333(24):1600–8.

14. Mulvey J, Padowitz A, Lindley-Jones M, Nickels R. Mycoplasma pneumoniae associated with Stevens Johnson syndrome. Anaesthesia and intensive care. 2007;35(3):414–7.

15. Forman R, Koren G, Shear NH. Erythema multiforme, Stevens-Johnson syndrome and toxic epidermal necrolysis in children: a review of 10 years’ experience. Drug safety. 2002;25(13):965–72.

16. Hoetzenecker W, Mehra T, Saulite I, Glatz M, Schmid-Grendelmeier P, Guenova E, et al. Toxic epidermal necrolysis. F1000Research. 2016;5:F1000 Faculty Rev-951.

17. Bettuzzi T, Lebrun-Vignes B, Ingen-Housz-Oro S, Sbidian E. Incidence, in-hospital and long-term mortality, and sequelae of epidermal necrolysis in adults. JAMA dermatology. 2024;160(12):1288–96.

18. Pereira FA, Mudgil AV, Rosmarin DM. Toxic epidermal necrolysis. Journal of the American Academy of Dermatology. 2007;56(2):181–200.

19. Surowiecka A, Barańska-Rybak W, Strużyna J. Multidisciplinary treatment in toxic epidermal necrolysis. International Journal of Environmental Research and Public Health. 2023;20(3):2217.

20. Heuer R, Paulmann M, Annecke T, Behr B, Boch K, Boos AM, et al. S3 guideline: Diagnosis and treatment of epidermal necrolysis (Stevens-Johnson syndrome and toxic epidermal necrolysis)–Part 1: Diagnosis, initial management, and immunomodulating systemic therapy. JDDG: Journal der Deutschen Dermatologischen Gesellschaft. 2024;22(10):1448–66.

21. Hama N, Aoki S, Chen C-B, Hasegawa A, Ogawa Y, Vocanson M, et al. Recent progress in Stevens–Johnson syndrome/toxic epidermal necrolysis: diagnostic criteria, pathogenesis and treatment. British Journal of Dermatology. 2025;192(1):9–18.

22. Hua-Ching C, Wang T-J, Lin M-H, Chen T-J. A review of the systemic treatment of Stevens–Johnson syndrome and toxic epidermal necrolysis. Biomedicines. 2022;10(9):2105.

23. Zhou J, Wang C-P, Li J, Zhang H-L, He C-X. Stevens-Johnson syndrome and toxic epidermal necrolysis associated with immune checkpoint inhibitors: a systematic review. Frontiers in Immunology. 2024;Volume 15 - 2024.

24. Torres-Navarro I, Briz-Redón Á, Botella-Estrada R. Systemic therapies for Stevens–Johnson Syndrome and Toxic Epidermal Necrolysis: a SCORTEN-based systematic review and meta-analysis. Journal of the European Academy of Dermatology and Venereology. 2021;35(1):159–71.

25. Fouchard N, Bertocchi M, Roujeau J-C, Revuz J, Wolkenstein P, Bastuji-Garin S. SCORTEN: A Severity-of-Illness Score for Toxic Epidermal Necrolysis. Journal of Investigative Dermatology. 2000;115(2):149–53.

26. Bansal S, Garg VK, Sardana K, Sarkar R. A clinicotherapeutic analysis of Stevens-Johnson syndrome and toxic epidermal necrolysis with an emphasis on the predictive value and accuracy of SCORe of Toxic Epidermal Necrolysis. Int J Dermatol. 2015;54(1):e18–26.

27. Torres-Navarro I, Briz-Redón Á, Botella-Estrada R. Accuracy of SCORTEN to predict the prognosis of Stevens-Johnson syndrome/toxic epidermal necrolysis: a systematic review and meta-analysis. J Eur Acad Dermatol Venereol. 2020;34(9):2066–77.

28. Nikitina E, Dushkin A, Streltsov Y, Andreev S, Kruglova T, Markina U, et al. Predictive value of a severity-of-illness score for toxic epidermal necrolysis (SCORTEN) factors for in-hospital mortality in Stevens-Johnson syndrome/toxic epidermal necrolysis. Front Med (Lausanne). 2025;12:1735242.

29. Erduran F, Adışen E, Emre S, Hayran Y, Başkan EB, Yazıcı S, et al. Evaluation of the Factors Influencing Mortality in Patients with Stevens-Johnson Syndrome and Toxic Epidermal Necrolysis: A Multicenter Study of 166 Patients. Dermatol Ther (Heidelb). 2024;14(6):1547–60.

30. Kridin K, Brüggen MC, Chua SL, Bygum A, Walsh S, Nägeli MC, et al. Assessment of Treatment Approaches and Outcomes in Stevens-Johnson Syndrome and Toxic Epidermal Necrolysis: Insights From a Pan-European Multicenter Study. JAMA Dermatol. 2021;157(10):1182–90.

31. Jangid NC, Choudhary AN, Shah BJ, Shah SR, Vyas HR, Mistry D. Clinico-Therapeutic Study of Stevens Johnson Syndrome-Toxic Epidermal Necrolysis and Prognostic Significance of SCORTEN in Indian Patients. Indian J Dermatol. 2024;69(1):24–31.

32. Abtahi-Naeini B, Dehghan MS, Paknazar F, Shahmoradi Z, Faghihi G, Sabzghabaee AM, et al. Clinical and Epidemiological Features of Patients with Drug-Induced Stevens-Johnson Syndrome and Toxic Epidermal Necrolysis in Iran: Different Points of Children from Adults. Int J Pediatr. 2022;2022:8163588.

33. Rattanakaemakorn P, Palakornkitti P, Pinyowiwat P, Jedee P, Thadanipon K. Chronic kidney disease is potentially an independent prognostic factor for death in Stevens-Johnson syndrome and toxic epidermal necrolysis patients. Front Med (Lausanne). 2022;9:939210.

34. Wasuwanich P, So JM, Chakrala TS, Chen J, Motaparthi K. Epidemiology of Stevens-Johnson syndrome and toxic epidermal necrolysis in the United States and factors predictive of outcome. JAAD Int. 2023;13:17–25.

35. Liu ZF, Yang H, Lin L, Tyagi A, Sylivris A, Shastry A, et al. SCORTEN and Novel Prognostic Markers in Stevens-Johnson Syndrome/Toxic Epidermal Necrolysis: A Systematic Review and Meta-Analysis. Australas J Dermatol. 2026;67(3):e143–e53.

36. Stewart TJ, Shah H, Frew J. Systematic review and meta-analysis of non-SCORTEN predictors of mortality in Stevens-Johnson syndrome and toxic epidermal necrolysis. Int J Dermatol. 2025;64(5):849–60.

37. Revuz J, Penso D, Roujeau JC, Guillaume JC, Payne CR, Wechsler J, Touraine R. Toxic epidermal necrolysis. Clinical findings and prognosis factors in 87 patients. Arch Dermatol. 1987;123(9):1160–5.

38. Hasegawa A, Abe R. Stevens-Johnson syndrome and toxic epidermal necrolysis: Updates in pathophysiology and management. Chin Med J (Engl). 2024;137(19):2294–307.

39. Jacobsen A, Olabi B, Langley A, Beecker J, Mutter E, Shelley A, et al. Systemic interventions for treatment of Stevens-Johnson syndrome (SJS), toxic epidermal necrolysis (TEN), and SJS/TEN overlap syndrome. Cochrane Database Syst Rev. 2022;3(3):Cd013130.

40. Heuer R, Paulmann M, Mockenhaupt M, Nast A. Systemic immunomodulating therapies for epidermal necrolysis (Stevens-Johnson syndrome/toxic epidermal necrolysis): A systematic review and meta-analysis. J Dtsch Dermatol Ges. 2026;24(1):34–42.

